# Women’s Reproductive Health in the Context of Armed Conflict, Forced Displacement, and Psychological Trauma in the Gaza Strip Following October 2023: A Convergent Mixed-Methods Study

**DOI:** 10.64898/2026.12.17.26369254

**Authors:** Khaled Ali Abu Ali

**Affiliations:** University College of Science and Technology

**Keywords:** Gaza Strip, Women’s Reproductive Health, Armed Conflict, Forced Displacement, Psychological Trauma, Maternal Health, Humanitarian Emergencies

## Abstract

**Background:** The ongoing conflict in the Gaza Strip since October 2023 has created unprecedented humanitarian challenges, including mass displacement, destruction of healthcare infrastructure, severe shortages of medical supplies, and restricted access to maternal and reproductive healthcare. These conditions may adversely affect women’s reproductive health and wellbeing.

**Objective:** To assess the effects of armed conflict, forced displacement, and psychological trauma on women’s reproductive health in the Gaza Strip and identify priorities for humanitarian response.

**Methods:** A convergent mixed-methods cross-sectional study was conducted between July and September 2026 in Al-Saftawi displacement camp and surrounding communities in North Gaza Governorate. Quantitative data were collected from 82 women of reproductive age who were pregnant or had experienced pregnancy during the conflict period. Qualitative data included 13 in-depth interviews with women, 11 interviews with healthcare providers, and one focus group discussion involving 11 women. Quantitative data were analyzed using descriptive statistics and Pearson’s chi-square tests, while qualitative data underwent thematic analysis.

**Results:** Most participants (81.7%) experienced displacement, reporting an average of 5.3 displacement episodes since October 2023. Continuous access to antenatal care was reported by only 34.1% of women. Pregnancy-related complications affected 74.4% of participants, including miscarriage (18.3%), preterm birth (15.9%), and stillbirth (13.4%). Nearly half reported disruption of family planning services, while 86.6% expressed a need for psychosocial support. Qualitative findings identified repeated displacement, healthcare disruption, insecurity, poor living conditions, food insecurity, and chronic psychological stress as major factors influencing reproductive health. Although quantitative associations were not statistically significant, qualitative evidence revealed complex pathways linking conflict-related experiences to adverse reproductive health outcomes.

**Conclusion:** Armed conflict, displacement, and psychological trauma have substantially affected women’s reproductive health in Gaza. Strengthening maternal and reproductive healthcare through integrated, gender-responsive interventions, including mental health support, nutrition assistance, social protection, and community outreach, is essential to mitigate the short- and long-term consequences of humanitarian crises.

## Introduction

Armed conflict remains one of the most significant threats to population health worldwide, disproportionately affecting women, children, and other vulnerable groups. Humanitarian emergencies frequently disrupt healthcare systems, damage critical infrastructure, reduce access to essential services, and increase exposure to violence, forced displacement, poverty, and psychological trauma. These conditions contribute to increased morbidity and mortality, particularly among women of reproductive age, whose health needs extend beyond routine healthcare to include maternal, reproductive, and psychosocial services (World Health Organization [WHO], 2024).

Reproductive health is a fundamental component of public health and encompasses physical, mental, and social wellbeing in all matters relating to the reproductive system. Access to quality reproductive healthcare services, including antenatal care, skilled birth attendance, emergency obstetric and newborn care, postnatal care, family planning, and psychosocial support, is essential for preventing adverse maternal and neonatal outcomes and promoting women’s overall wellbeing. During humanitarian crises, maintaining continuity of these services becomes increasingly difficult due to insecurity, population displacement, infrastructure destruction, shortages of healthcare personnel, and interruptions in medical supply chains (United Nations Population Fund [UNFPA], 2020; WHO, 2024).

Recognizing the importance of reproductive healthcare during emergencies, the Inter-Agency Working Group on Reproductive Health in Crises has established the Minimum Initial Service Package (MISP) as a global standard for sexual and reproductive health interventions in humanitarian settings. The MISP emphasizes continuity of lifesaving maternal and reproductive healthcare services, prevention of gender-based violence, family planning provision, and emergency obstetric care. Despite these guidelines, implementation remains challenging in conflict-affected environments where health systems are weakened or partially collapsed (Inter-Agency Working Group on Reproductive Health in Crises [IAWG], 2023).

Since October 2023, the Gaza Strip has experienced one of the most severe humanitarian crises in its contemporary history. Escalating military operations have resulted in extensive destruction of civilian infrastructure, large-scale population displacement, shortages of food, water, medicines, and fuel, and substantial disruption of healthcare services. According to reports from international humanitarian organizations, healthcare facilities have experienced repeated interruptions due to infrastructure damage, shortages of healthcare personnel, supply-chain disruptions, and limited operational capacity. These challenges have significantly affected access to maternal and reproductive healthcare services for women and girls across the Gaza Strip.

Women have been particularly affected by the humanitarian consequences of the conflict. Repeated displacement, overcrowded shelter conditions, inadequate sanitation, food insecurity, and restricted access to healthcare have created substantial risks for maternal and reproductive health. Pregnant women face increased vulnerability to adverse pregnancy outcomes, including miscarriage, preterm birth, stillbirth, maternal malnutrition, anemia, and other obstetric complications. Simultaneously, disruptions in family planning services and shortages of reproductive health commodities may compromise reproductive autonomy and increase unmet healthcare needs.

In addition to physical health challenges, women in conflict settings frequently experience psychological distress resulting from exposure to traumatic events, loss of family members, destruction of homes, displacement, insecurity, and uncertainty regarding the future. Numerous studies have demonstrated associations between chronic stress during pregnancy and adverse maternal and neonatal outcomes, including miscarriage, preterm birth, low birth weight, and impaired maternal wellbeing. Psychological distress may also influence healthcare-seeking behavior, social functioning, family relationships, and overall quality of life. Consequently, mental health and reproductive health should be considered interconnected dimensions of women’s wellbeing during humanitarian emergencies.

Recent reports from UN Women and UNFPA have highlighted the disproportionate impacts of the Gaza crisis on women and girls, documenting increasing concerns regarding maternal health, reduced access to antenatal care, interruptions in reproductive healthcare services, and widespread psychosocial needs. However, despite growing international attention, empirical evidence examining the combined effects of war, displacement, healthcare disruption, and psychological trauma on women’s reproductive health in Gaza remains limited. Most available information is derived from humanitarian situation reports, while community-based studies exploring both health outcomes and lived experiences remain scarce.

Understanding how conflict-related factors influence reproductive health is essential for informing humanitarian responses, strengthening health system recovery efforts, and developing interventions capable of addressing the complex needs of women affected by war and displacement. Evidence generated directly from affected communities is particularly important for ensuring that policies and programmes reflect the realities experienced by women living in crisis settings.

This study therefore sought to examine the impact of war, displacement, and psychological trauma on women’s reproductive health in the Gaza Strip through a convergent mixed-methods approach. By integrating quantitative and qualitative evidence, the study provides a comprehensive assessment of reproductive health outcomes, healthcare access, psychosocial wellbeing, and priority support needs among women affected by the ongoing conflict.

## Study Objectives

### General Objective

To assess the impact of war, displacement, and psychological trauma on women’s reproductive health in the Gaza Strip.

### Specific Objectives

1. To assess the impact of war and displacement on women’s access to antenatal care, safe delivery services, and family planning services in Gaza.
2. To examine the effects of psychological trauma, stress, and grief on reproductive health outcomes and maternal wellbeing.
3. To explore women’s and healthcare providers’ experiences regarding reproductive healthcare service delivery and utilization during the conflict.
4. To identify priority interventions for strengthening maternal and reproductive healthcare services during humanitarian emergencies.

## Materials and Methods

### Study Design

This study employed a convergent mixed-methods cross-sectional design to examine women’s reproductive health experiences in the context of armed conflict, forced displacement, and psychological trauma in the Gaza Strip following October 2023. The mixed-methods approach was selected to provide a comprehensive understanding of reproductive health challenges by combining quantitative information on healthcare utilization and pregnancy-related experiences with qualitative accounts from affected women and healthcare providers.

The quantitative and qualitative components were conducted during the same overall study period and analyzed separately before being integrated during interpretation. The quantitative component examined sociodemographic characteristics, displacement experiences, maternal healthcare utilization, pregnancy outcomes, family planning, psychological wellbeing, and priority support needs. The qualitative component explored women’s lived experiences and healthcare providers’ perspectives on reproductive health service delivery during the humanitarian emergency.

Integration of the two components enabled comparison of reported patterns and individual experiences, providing contextual explanations for the quantitative findings.

### Study Setting and Period

The study was conducted between July and September 2026 in Al-Saftawi displacement camp and surrounding communities in North Gaza Governorate, Gaza Strip.

The study setting was selected because it represents a conflict-affected and displacement-affected environment characterized by population movement, disruption of essential healthcare services, overcrowded living conditions, food insecurity, and significant psychosocial challenges. At the time of data collection, the area was estimated to host approximately 760 displaced families living in temporary shelters, displacement camps, partially damaged houses, and other forms of temporary accommodation.

### Study Population

The study population comprised women of reproductive age (15–49 years) who were currently pregnant or had experienced pregnancy during the conflict period. The qualitative component additionally included healthcare providers involved in maternal and reproductive healthcare services in the affected communities.

The quantitative survey included 82 women. The qualitative component comprised 13 in-depth interviews with women, 11 interviews with healthcare providers, and one focus group discussion (FGD) involving 11 women.

### Eligibility Criteria

Women were eligible to participate in the quantitative component if they were aged 15–49 years, were currently pregnant or had experienced pregnancy during the conflict period, resided in Al-Saftawi displacement camp or surrounding communities, and agreed to participate voluntarily.

Women who had never experienced pregnancy, were unable to participate in the interview, or did not agree to participate were not included.

Healthcare providers were eligible for qualitative interviews if they were involved in the delivery or management of maternal and reproductive healthcare services in the conflict-affected setting and agreed to participate.

### Sampling Strategy and Sample Size

A non-probability convenience sampling approach was used because of the exceptional humanitarian and security conditions in the Gaza Strip. Repeated displacement, insecurity, restricted population mobility, damaged infrastructure, and limited access to affected communities made the establishment of a comprehensive sampling frame and implementation of probability-based household sampling impractical.

Potential participants were approached through community leaders, camp focal points, community health workers, and local healthcare facilities. Women who met the eligibility criteria and were accessible during the data-collection period were invited to participate. Participation was voluntary.

The final quantitative sample consisted of 82 women. The qualitative sample included 13 women interviewed individually, 11 healthcare providers interviewed individually, and 11 women participating in one FGD. The qualitative component was designed to capture different perspectives on reproductive health experiences, access to healthcare, and challenges affecting service delivery during the conflict.

Given the operational constraints and the non-probability sampling approach, the sample size reflects the number of eligible and accessible participants recruited during the study period rather than a probability-based estimate of the wider population. Accordingly, the findings are interpreted as describing the experiences of the participating women and healthcare providers and are not intended to provide statistically representative estimates for all women in the Gaza Strip.

## Data Collection Instruments

### Quantitative Questionnaire

Quantitative data were collected using a structured, interviewer-administered questionnaire developed with reference to World Health Organization (WHO) reproductive health assessment tools, United Nations Population Fund (UNFPA) reproductive health emergency guidelines, Minimum Initial Service Package (MISP) indicators, and relevant published literature on reproductive health in humanitarian settings.

The questionnaire was developed in English and translated into Arabic for administration in the local context. It covered eight main domains:

1. Sociodemographic characteristics.
2. Displacement history and living conditions.
3. Maternal healthcare utilization.
4. Pregnancy characteristics and outcomes.
5. Access to family planning services.
6. Delivery and postnatal care.
7. Psychological wellbeing.
8. Priority reproductive health and support needs.

The questionnaire included questions addressing women’s experiences of displacement, continuity of antenatal care, pregnancy-related complications, access to delivery and postnatal services, family planning disruptions, and perceived psychological and social support needs.

Psychological wellbeing was examined through participants’ reported experiences and perceived support needs in the context of conflict and displacement. These responses were treated as self-reported experiences rather than clinical diagnoses of mental health disorders.

### Qualitative Interview and Focus Group Guides

Semi-structured guides were used for individual interviews and the FGD. The guides were designed to explore issues that could not be fully captured through structured questionnaire responses and to provide contextual information about women’s reproductive health experiences.

The women’s interview guide explored experiences of armed conflict and displacement, access to maternal and reproductive healthcare, pregnancy and childbirth during the conflict, family planning, psychological wellbeing, coping strategies, social support, and priority humanitarian and healthcare needs.

The healthcare-provider interview guide focused on the availability and continuity of reproductive health services, effects of conflict on healthcare facilities and service delivery, workforce and operational challenges, the reproductive health needs of affected women, and possible approaches to improving service provision in humanitarian settings.

The FGD explored shared experiences and community perspectives concerning reproductive health challenges, access to healthcare, living conditions, psychosocial wellbeing, available support mechanisms, and priority needs among displaced and conflict-affected women.

### Data Collection Procedures

Data were collected by trained field researchers familiar with the humanitarian context and the local community. The quantitative questionnaire was administered through face-to-face interviews. This approach was considered appropriate given the prevailing emergency conditions, variation in literacy levels, and the practical limitations associated with self-administered questionnaires in displacement settings.

The qualitative component consisted of individual interviews with women and healthcare providers and one FGD with women. Discussions were conducted in private locations whenever possible to support confidentiality and encourage participants to share their experiences freely. The qualitative interviews provided opportunities to explore sensitive issues, including pregnancy-related challenges, healthcare disruptions, displacement experiences, and psychological distress.

Before participation, respondents were informed about the purpose of the study, the voluntary nature of participation, confidentiality arrangements, and their right to decline participation. Verbal informed consent was obtained before data collection in accordance with the study’s approved ethical procedures.

### Data Management and Quality Assurance

Quantitative information was reviewed and organized before statistical analysis. Data were examined for completeness and consistency, and responses were categorized according to the study variables and questionnaire domains.

Qualitative information was organized according to the source of data, distinguishing individual interviews with women, interviews with healthcare providers, and the FGD. The analysis focused on participants’ accounts and recurring patterns relevant to the research objectives.

To maintain confidentiality, personal identifying information was not included in the analytical dataset or reported findings. Quantitative and qualitative information was handled as research data and used for the purposes of the study.

### Quantitative Data Analysis

Quantitative data were analyzed using the Statistical Package for the Social Sciences (SPSS). Descriptive statistics were used to summarize sociodemographic characteristics, displacement experiences, reproductive health indicators, healthcare utilization, pregnancy outcomes, and psychosocial support needs.

Categorical variables were presented as frequencies and percentages. Continuous variables were summarized using means and standard deviations or medians and minimum–maximum values, as appropriate to the nature and distribution of the variables.

Pearson’s chi-square tests were used to examine selected associations between categorical variables, including relationships involving displacement experiences, maternal healthcare utilization, pregnancy-related complications, and reported psychosocial support needs.

Statistical significance was defined using a two-sided p-value of less than 0.05.

The analyses were exploratory and intended to identify patterns within the study sample. Given the relatively small sample size and non-probability sampling strategy, statistical findings were interpreted cautiously. The results were not considered evidence of causal relationships or population-level prevalence.

### Qualitative Data Analysis

Qualitative findings were analyzed using thematic analysis following the six-phase framework developed by Braun and Clarke. An inductive approach was used to identify patterns and themes emerging from participants’ accounts.

The analytical process involved six stages:

1. **Familiarization with the data:** Reviewing the qualitative material to develop an overall understanding of participants’ experiences and identify recurring issues.
2. **Generating initial codes:** Identifying meaningful segments of the data related to reproductive health, displacement, healthcare access, psychological wellbeing, and support needs.
3. **Searching for themes:** Grouping related codes into broader categories and potential themes.
4. **Reviewing themes:** Examining the relationships between codes and themes and assessing their relevance to the research questions.
5. **Defining and naming themes:** Clarifying the central meaning and scope of each theme.
6. **Producing the report:** Presenting the final themes and interpreting them in relation to the study objectives and quantitative findings.

The analysis considered perspectives from women, healthcare providers, and the FGD to identify common experiences as well as differences between individual and service-provider perspectives. The qualitative findings were used to provide context and explanations for the quantitative patterns and to identify experiences that may not have been fully captured by the structured questionnaire.

### Integration of Quantitative and Qualitative Findings

Consistent with the convergent mixed-methods design, quantitative and qualitative findings were integrated during the interpretation stage.

The quantitative component provided information on the distribution of reported reproductive health challenges, displacement experiences, maternal healthcare utilization, pregnancy outcomes, and psychosocial support needs. The qualitative component contributed contextual understanding of these findings by examining women’s lived experiences and healthcare providers’ observations of service delivery challenges.

Integration involved comparing the findings across the two components to identify areas of convergence, complementarity, and divergence. Convergence referred to findings in which qualitative accounts supported patterns observed in the quantitative data. Complementarity referred to qualitative explanations that added depth and context to quantitative results.

Divergence referred to differences between the findings that required cautious interpretation.

This integration provided a broader understanding of women’s reproductive health experiences in the study setting during the conflict period.

### Ethical Considerations

Ethical approval was obtained from the Health Research Ethics Helsinki Committee of the Palestinian Health Research Council under approval number PHRC/HC/1399/26.

Participation was voluntary, and verbal informed consent was obtained before data collection in accordance with the approved study procedures. Participants were informed about the study objectives, the nature of their participation, confidentiality measures, and their right to decline or withdraw without consequences.

No personal identifying information was included in the analytical dataset or reported findings. Given the sensitive nature of the research, particular attention was paid to privacy, confidentiality, and minimizing potential psychological discomfort during interviews and group discussions. Participants who appeared to require additional psychosocial support were provided with information about available support services whenever feasible.

### Funding

This study was supported through a research grant from the Ministry of Education and Higher Education (MoEHE), Palestine, in collaboration with funding from the United Nations Population Fund (UNFPA). The funding supported research implementation and related activities. The funding organizations had no role in the study design, data analysis, interpretation of findings, manuscript preparation, or publication decisions.

## Results

### Participant Characteristics

A total of 82 women of reproductive age participated in the quantitative survey. The qualitative component included 13 in-depth interviews with women, 11 in-depth interviews with healthcare providers, and one focus group discussion involving 11 women. Together, these data sources provided complementary perspectives on the reproductive health experiences of women affected by conflict and displacement in the Gaza Strip.

Participants had a mean age of 30.1 years (range: 17–44 years). Most respondents were married (84.1%), while 8.5% were widowed and 7.3% were divorced. Educational attainment was relatively high, with 39.0% reporting university education and a further 39.0% reporting completion of secondary education. Slightly more than half of participants resided in Gaza Governorate (51.2%), while 48.8% resided in North Gaza Governorate.

### Displacement and Housing Conditions

Displacement was a defining experience among study participants. Overall, 81.7% of women reported being displaced at least once since October 2023, while only 18.3% reported remaining in their original place of residence.

Participants reported experiencing an average of 5.3 displacement episodes, with some women reporting displacement as many as nine times. The mean household size was 4.2 persons, ranging from one to eight household members.

Accommodation arrangements reflected prolonged housing instability. Camps represented the most common housing arrangement (37.7%), followed by damaged houses (22.0%), accommodation with relatives (22.0%), and collective shelters (18.3%). These findings demonstrate the widespread and repeated disruption to living conditions experienced by women throughout the conflict.

### Pregnancy and Maternal Health Characteristics

At the time of data collection, 64.6% of participants were pregnant, while 35.4% were not pregnant but had experienced pregnancy during the conflict period. Approximately 60% reported at least one pregnancy during the conflict period.

The average number of antenatal care visits reported by participants was 5.7 visits, with attendance ranging from zero to nine visits. Although some women maintained regular healthcare contact, substantial variation in service utilization was observed.

### Access to Maternal Healthcare Services

Access to maternal healthcare services was severely disrupted during the conflict. Only 34.1% of participants reported uninterrupted access to antenatal care throughout pregnancy. In contrast, 43.9% reported intermittent access, 15.9% reported rare access, and 6.1% reported no access to antenatal care services.

Government clinics remained the primary source of antenatal care, serving 42.7% of participants. Healthcare services were also provided through NGO clinics (24.4%), hospitals (19.5%), UNRWA clinics (8.5%), and private healthcare facilities (2.4%).

The findings indicate that although maternal healthcare services remained partially operational, many women experienced disruptions that affected continuity of care and routine pregnancy monitoring.

### Barriers to Accessing Maternal Healthcare

Participants reported numerous barriers affecting healthcare utilization.

The most commonly reported barriers included:

- Security concerns (22.0%).
- Destruction of healthcare facilities (20.7%).
- Transportation difficulties (18.3%).
- Medication shortages (17.1%).
- Financial constraints (14.6%).
- Repeated displacement (3.7%).
- Healthcare workforce shortages (3.7%).

These findings suggest that both health system factors and broader humanitarian conditions limited access to essential reproductive healthcare services during the conflict.

### Pregnancy Outcomes and Complications

Pregnancy complications were highly prevalent among participants. Overall, 74.4% reported experiencing at least one pregnancy-related complication during the conflict period.

Reported outcomes included:

- Miscarriage (18.3%).
- Preterm birth (15.9%).
- Stillbirth (13.4%).
- Other pregnancy-related complications (26.8%).

Only 25.6% of participants reported experiencing no pregnancy complications.

The high prevalence of adverse pregnancy outcomes suggests substantial reproductive health consequences associated with displacement, healthcare disruption, food insecurity, and psychosocial stress.

### Family Planning Services

Family planning services experienced significant disruption during the conflict.

Among participants:

- 53.7% reported that family planning services remained available.
- 42.7% reported partial availability.
- 3.6% reported complete absence of services.

Although family planning services continued to operate for some women, the findings indicate reduced accessibility and inconsistent availability throughout the emergency period.

### Delivery and Postnatal Care

Delivery services continued to be provided through multiple health facilities despite the humanitarian crisis.

Nearly half of deliveries occurred in hospitals (47.6%), while 40.2% occurred in field hospitals and 12.2% occurred in primary healthcare facilities.

Skilled birth attendance was reported by 62.2% of participants. However, 13.4% reported no skilled birth attendance, while approximately one-quarter were uncertain regarding the qualifications of birth attendants.

Postnatal care coverage remained relatively high, with 85.4% reporting receipt of postnatal care services. Among women who received care, perceptions of service quality were generally positive, with 37.8% rating services as good, 32.9% as moderate, and 22.0% as excellent.

### Psychological Wellbeing and Support Needs

Psychological distress emerged as one of the most prominent findings of the study.

A total of 86.6% of participants reported needing psychosocial support. Commonly reported experiences included:

- Anxiety.
- Fear.
- Sadness.
- Hopelessness.
- Sleep disturbances.
- Emotional exhaustion.
- Persistent uncertainty.

Family and community support systems were not universally available. Only 51.2% reported receiving adequate family or community support, while 48.8% indicated the absence of meaningful emotional or social support.

These findings highlight the substantial psychosocial burden associated with prolonged conflict and displacement.

### Priority Humanitarian Support Needs

Participants identified multiple urgent needs extending beyond healthcare services.

The most frequently identified priorities included:

- Financial assistance.
- Psychological support.
- Food assistance.
- Emotional support.
- Essential medications.
- Nutritional supplements.
- Improved healthcare access.

These priorities demonstrate the interconnected nature of reproductive health, economic vulnerability, food security, and psychosocial wellbeing during humanitarian emergencies.

### Inferential Statistical Analysis

#### Association Between Psychosocial Support Needs and Pregnancy Complications

Pearson’s Chi-square analysis was conducted to examine the relationship between psychosocial support needs and pregnancy complications.

No statistically significant association was observed (χ^2^ = 0.87, p = 0.35).

Although women experiencing pregnancy complications frequently reported psychosocial distress, the relationship did not reach statistical significance within the study sample.

#### Association Between Displacement and Antenatal Care Access

A second Pearson’s Chi-square analysis examined the association between displacement status and antenatal care access.

No statistically significant association was identified (χ^2^ = 1.38, p = 0.24).

Interpretation of this finding should be undertaken cautiously because displacement affected the vast majority of participants, thereby limiting variability required for robust statistical comparison.

#### Interpretation of Inferential Findings

The absence of statistically significant associations should not be interpreted as evidence of no relationship between conflict-related experiences and reproductive health outcomes. The relatively small sample size and near-universal exposure to conflict, displacement, and psychological distress may have reduced statistical power.

Importantly, descriptive and qualitative findings consistently indicated substantial adverse effects of conflict on women’s reproductive health and wellbeing.

#### Qualitative Findings

Analysis of interviews and focus group discussions identified six major themes describing women’s reproductive health experiences during the conflict.

##### Theme 1: Displacement and Living Conditions

Displacement emerged as the most pervasive experience among participants. Women described repeated movement between shelters, camps, relatives’ homes, and damaged residences.

Participants emphasized the challenges associated with overcrowding, lack of privacy, poor sanitation, food insecurity, and housing instability. Many women perceived displacement as a direct contributor to deteriorating health and wellbeing.

Repeated displacement was also reported to interfere with continuity of healthcare and medication access and contributed to feelings of insecurity and uncertainty.

##### Theme 2: Access to Maternal and Reproductive Healthcare

Women consistently described disruptions in access to antenatal care, delivery services, family planning, postnatal care, laboratory investigations, and essential medications.

Barriers included insecurity, transportation difficulties, destruction of healthcare facilities, medicine shortages, overcrowding, and financial hardship.

Healthcare providers similarly reported unprecedented operational pressures due to increased demand and declining resources.

##### Theme 3: Pregnancy Outcomes and Maternal Health

Participants frequently described experiences of fatigue, malnutrition, anemia, hypertension, vaginal bleeding, threatened miscarriage, and premature labor.

Women consistently linked these complications to stress, inadequate nutrition, displacement, and challenges accessing healthcare services.

Healthcare providers also reported observing increasing numbers of high-risk pregnancies and severe maternal complications during the conflict period.

##### Theme 4: Family Planning and Reproductive Decision-Making

Women reported disruptions in contraceptive availability, reproductive health counseling, and family planning services.

Many participants indicated that insecurity, housing instability, financial hardship, and uncertainty regarding healthcare access influenced reproductive decision-making. Several women described delaying pregnancy because of concerns regarding their ability to access care during the crisis.

##### Theme 5: Psychological Trauma and Wellbeing

Psychological distress was a dominant theme across interviews and focus groups.

Participants described chronic fear, anxiety, grief, emotional exhaustion, uncertainty, and concern regarding the safety of family members.

Healthcare providers similarly reported increasing presentations of anxiety, depressive symptoms, traumatic stress reactions, and emotional distress among pregnant women.

The findings indicate that psychological wellbeing is closely intertwined with maternal health experiences during prolonged conflict.

##### Theme 6: Community Support and Priority Needs

Participants emphasized the importance of social support, humanitarian assistance, and community solidarity in promoting resilience.

Women identified priorities including:

- Food assistance.
- Nutritional supplements.
- Financial support.
- Healthcare access.
- Medication support.
- Safe shelter.
- Psychosocial services.

Healthcare providers advocated for integrated responses combining reproductive healthcare, mental health support, nutrition interventions, and social protection measures.

#### Integration of Quantitative and Qualitative Findings

Integration of findings demonstrated strong convergence across data sources.

Quantitative findings revealed:

- High levels of displacement.
- Significant barriers to healthcare access.
- High prevalence of pregnancy complications.
- Disruption of family planning services.
- Widespread psychosocial distress.

Qualitative findings provided contextual explanations for these outcomes and demonstrated how displacement, insecurity, healthcare disruption, poor living conditions, food insecurity, and psychological trauma interacted to influence women’s reproductive health.

Taken together, the results indicate that reproductive health outcomes during humanitarian emergencies are shaped by multiple interconnected social, economic, psychological, and health-system factors. The findings support the need for integrated interventions that simultaneously address maternal healthcare, mental health, nutrition, social protection, and community-based support systems.

## Discussion

### Principal Findings

This study examined the impact of war, displacement, and psychological trauma on women’s reproductive health in the Gaza Strip during an ongoing humanitarian crisis. The findings demonstrate substantial disruption of maternal and reproductive healthcare services, high levels of forced displacement, widespread psychological distress, and a high prevalence of pregnancy-related complications among women affected by the conflict. The integration of quantitative and qualitative evidence suggests that reproductive health outcomes are shaped by the interaction of healthcare system disruption, deteriorating living conditions, food insecurity, repeated displacement, and prolonged psychological stress.

A key finding was the extent of displacement experienced by participants, with most women reporting multiple displacement episodes during the study period. Displacement was consistently associated with housing instability, reduced healthcare access, and increased psychosocial vulnerability. Furthermore, only one-third of participants reported uninterrupted access to antenatal care, while nearly three-quarters reported at least one pregnancy-related complication. Psychological distress was also highly prevalent, with most participants expressing a need for psychosocial support. Together, these findings indicate that conflict-related disruptions have affected both the physical and psychosocial dimensions of reproductive health.

### Public Health and Humanitarian Implications

The findings have important implications for humanitarian programming, health system recovery efforts, and public health policy. First, reproductive healthcare services should be recognized as essential components of humanitarian response rather than secondary or recovery-phase interventions. Continuity of antenatal care, emergency obstetric care, postnatal services, and family planning is critical for preventing avoidable maternal and neonatal morbidity and mortality.

Second, the high burden of psychological distress identified in this study highlights the need to integrate mental health and psychosocial support within maternal and reproductive healthcare services. Screening for psychological distress, referral mechanisms, community-based support interventions, and trauma-informed approaches should be incorporated into routine service delivery.

Third, the findings underscore the importance of addressing social determinants of reproductive health during humanitarian emergencies. Health outcomes cannot be separated from housing insecurity, food shortages, poverty, transportation barriers, and social support systems. Multisectoral interventions involving health, nutrition, protection, and social assistance sectors are therefore required to address the complex needs of conflict-affected women.

### Integrated Psychosocial–Reproductive Health Framework

An important outcome of this study was the development of an Integrated Psychosocial–Reproductive Health Framework designed to strengthen care for women affected by conflict and displacement. The framework integrates reproductive healthcare, psychosocial assessment, trauma-informed care, referral mechanisms, community outreach, and follow-up systems. By addressing reproductive health and psychosocial wellbeing simultaneously, the framework provides a practical model for service delivery in humanitarian settings.

Although the framework was informed by empirical findings from the current study, additional implementation research is required to evaluate its feasibility, effectiveness, and scalability across diverse humanitarian contexts.

### Strengths and Limitations

This study contributes locally generated evidence on the reproductive health consequences of conflict among women in Gaza and represents one of the few mixed-methods investigations conducted during the current humanitarian crisis. The integration of quantitative and qualitative data strengthened interpretation of findings and provided a comprehensive understanding of women’s experiences and healthcare challenges.

Several limitations should be considered. Convenience sampling may have introduced selection bias and limits the generalizability of findings. The relatively small sample size may have reduced statistical power to detect significant associations between variables. The cross-sectional design prevents causal inference, and self-reported information may be affected by recall bias. Additionally, the study was conducted in a single geographic area and may not fully capture experiences across the Gaza Strip.

## Conclusion

This study demonstrates that war, displacement, and psychological trauma have substantially affected women’s reproductive health in the Gaza Strip. High levels of displacement, disruption of maternal healthcare services, pregnancy-related complications, and widespread psychosocial distress highlight the profound consequences of the ongoing humanitarian crisis for women of reproductive age.

The findings indicate that reproductive health outcomes are shaped by interconnected factors, including healthcare access, food insecurity, housing instability, economic hardship, and psychological stress. These challenges underscore the need for integrated and gender-responsive interventions that address both health needs and broader social determinants of wellbeing.

The study also proposes an Integrated Psychosocial–Reproductive Health Framework as a practical approach for strengthening reproductive healthcare delivery in humanitarian settings. Future efforts should focus on maintaining essential maternal health services, integrating mental health and psychosocial support, and strengthening multisectoral responses to improve health outcomes among conflict-affected women.

### Practice and Policy Implications

- Maintain access to antenatal, delivery, postnatal, and family planning services during humanitarian emergencies.
- Integrate mental health and psychosocial support into maternal and reproductive healthcare programmes.
- Strengthen mobile outreach services and referral systems for displaced populations.
- Prioritize pregnant and lactating women within nutrition, food assistance, and social protection interventions.
- Evaluate and refine the proposed Integrated Psychosocial–Reproductive Health Framework through implementation research.

## Data Availability

Data Availability Statement The data underlying this study contain sensitive information related to women's reproductive health, pregnancy outcomes, displacement experiences, and psychosocial wellbeing in the Gaza Strip. Due to the sensitive nature of the information and the ethical obligations to protect the privacy and confidentiality of participants, the dataset cannot be made publicly available without restriction. A de-identified dataset may be made available upon reasonable request to the corresponding author, subject to approval by the relevant research ethics authority and the implementation of appropriate safeguards to prevent the identification of individual participants. The qualitative interview and focus group transcripts will not be shared publicly because they may contain potentially identifiable or highly sensitive personal information. The authors are committed to supporting responsible data sharing while ensuring the protection, dignity, and confidentiality of the study participants.

